# Risk Trajectories of Internalizing and Externalizing Disorders Among Children and Adolescents Following Sibling Mental Disorders

**DOI:** 10.64898/2026.12.17.26370727

**Authors:** Wen Yang, Kaisla Komulainen, Mai Gutvilig, Jussi Alho, Marko Elovainio, Christian Hakulinen

## Abstract

**Importance:** Although mental disorders cluster among siblings, it remains unclear whether the risks of internalizing and externalizing disorders vary with the time elapsed since a sibling’s diagnosis during childhood or adolescence.

**Objective:** To examine how relative and absolute risks of internalizing and externalizing disorders vary with time since a sibling’s mental disorder diagnosis.

**Design:** Register-based cohort study.

**Setting:** Finland.

**Participants:** Individuals born in Finland between 2006 and 2017, followed from age 1 year (or the first sibling’s first birthday, whichever occurred later) until diagnosis of an internalizing or externalizing disorder, death, emigration, or December 31, 2023.

**Exposure:** A sibling’s first diagnosis of an internalizing or externalizing disorder occurring after follow-up began.

**Main Outcomes and Measures:** Internalizing and externalizing disorders. Time-varying associations were estimated using flexible parametric survival models with multiple timescales, and cumulative incidences were estimated using multistate competing-risk analyses.

**Results:** The analytical cohort included 364 466 (50.9% male) individuals (median age at start of follow-up, 1.0 [IQR, 1.0–3.1]). Hazard ratios for an internalizing disorder increased gradually over time following a sibling’s mental disorder diagnosis, regardless of the sibling’s diagnostic category. Hazard ratios for externalizing disorders followed an inverted U-shaped pattern following a sibling’s diagnosis of an externalizing disorder and increased over time following a sibling’s internalizing disorder diagnosis. By age 17 years, cumulative incidences of internalizing and externalizing disorders were 40.2% and 34.9% following a sibling’s internalizing disorder, and 33.2% and 48.9% following a sibling’s externalizing disorder. The corresponding estimates among children without an affected sibling were 15.3% and 14.1%, and 14.9% and 12.9%, respectively.

**Conclusions and Relevance:** A sibling’s mental disorder diagnosis was associated with higher risks of internalizing and externalizing disorders in children and adolescents. Although the magnitude and temporal patterns varied by sibling diagnosis and outcome, associations persisted over an extended period, suggesting potential value in long-term clinical surveillance and family-centered mental health support.

## Introduction

Mental disorders are increasingly prevalent among children and adolescents and are associated with a substantial reduction in quality of life and disabilities for the affected individuals and their family members^1,2^. Although family influences on youth mental health have been widely studied^3–5^, the role of sibling relationships has received comparatively less attention. As siblings share genetic and environmental factors and often spend extensive time together during the formative years of childhood and adolescence^6,7^, the sibling context should be considered alongside, yet distinct from, the well-established influences of parents^8^.

While previous studies of mental disorders among siblings primarily focused on the genetic and shared environmental factors associated with mental disorders^9–14^, less is known about how a sibling’s mental disorder diagnosis is associated with the timing and trajectories of psychopathology in their co-siblings. Existing studies^9–14^ have also largely focused on individual diagnostic categories, despite evidence that symptoms during childhood and adolescence are often heterogeneous and transient, and do not map cleanly onto diagnostic classifications^15,16^. These limitations have motivated a shift towards broader dimensions of psychopathology, including a general psychopathology factor and more specific dimensions such as internalizing and externalizing, which may better capture the common and co-occurring features of emotional and behavioral problems during childhood and adolescence^17,18^. Furthermore, prior studies have predominantly reported relative measures of associations, whereas absolute risk estimates could provide relevant information more readily interpretable in clinical and policy contexts^19^. Population-based estimates of such risks remain lacking.

Using nationwide primary and secondary health care register data, we examined (A) time-varying associations between a sibling’s mental disorder and risks of internalizing and externalizing disorders in co-siblings, and (B) cumulative incidences (absolute risks) in children and adolescents with and without an affected sibling.

## Methods

### Study population

This cohort study used data from multiple national registers, linked through pseudonymized unique personal identification numbers assigned to all residents in Finland (**appendix1** in the Supplement provides a detailed description of the utilized registers). We used the FOLK (a Finnish acronym which stands for population data) longitudinal data modules maintained by Statistics Finland and identified all individuals born in Finland between 2006 and 2017 (N=692 851). Sibling relationships were established by linking individuals who shared the same biological mother and father identifiers, with all identified siblings included in the study populations. We included the 382 397 individuals who had at least one sibling and whose oldest sibling was born on or after January 1^st^, 2006.

Records of mental disorders were identified from the Care Register for Health Care and the Register of Primary Health Care Visits using the *International Classification of Disease*, *Tenth revision* (*ICD-10*) codes and the corresponding *International Classification of Primary Care, second revision* (*ICPC-2*) codes. These two registers were pre-processed to improve the accuracy of mental disorder diagnoses, as described previously^20^. We excluded individuals who died or emigrated before the start of follow-up (n=367). To enable estimation of incident outcomes and to ensure that participants were free of diagnosed mental disorders at baseline, we excluded individuals who had a diagnosis of any mental disorder before follow-up began (n=6 584). Furthermore, we excluded individuals who were born after their siblings’ diagnosis of any mental disorder (n=4 894) because the duration between the sibling’s diagnosis and the individual’s birth was various, and the sibling’s mental disorder may have evolved during that interval (e.g., recovery or recurrence), making exposure status incomparable to that of individuals who were alive at the time of the diagnosis. We excluded children who had no eligible siblings after the preceding criteria were applied (n=5 863). Finally, we excluded individuals whose sibling had received a diagnosis of an internalizing or externalizing disorder (n=223) before the start of follow-up. The final analytic cohorts for sibling internalizing disorders and externalizing disorders comprised 364 466 individuals.

The process for the study cohort selection is shown in **eFigure 1** in the Supplement. To ensure that each index child had at least one sibling who was at risk of receiving a diagnosis of a mental disorder at the start of follow-up, follow-up began on the first birthday of the index child’s eldest sibling or when the index child reached age 1 year, whichever occurred later. The age 1-year threshold reflected the earliest age at which the exposure sibling was considered at risk of receiving a diagnosis of any mental disorder^3^. The age 1-year threshold was chosen to ensure that the index child was at risk of developing the internalizing or externalizing disorders defined as study outcomes^21^. The eldest sibling was defined relative to the index child as their oldest sibling. For example, for a first-born index child, the eldest sibling was the second-born child. The follow-up ended at the first diagnosis of the examined mental disorder, the date of death, emigration, or December 31^st^, 2023, whichever occurred first.

The study plan was approved by The Ethics Committee of the Finnish Institute of Health and Welfare (THL/184/6.02.01/2023§933). Informed consent is not required for register-based research in Finland. This study followed the Strengthening the Reporting of Observational Studies in Epidemiology (STROBE) reporting guideline.

### Ascertainment of Outcomes

Internalizing disorders (ID) were defined as the first recorded diagnoses of mood disorders (ICD-10: F30–39), anxiety disorders (F40–48), childhood-onset emotional and social functioning disorders (F93–94), whichever occurred first. A similar approach was used to define externalizing disorders (ED) (substance use disorders, F10–19; disruptive behavior disorders, F90–92). The number of people with first recorded diagnoses of internalizing and externalizing disorders during follow-up is provided in **eTable 1**. The onset date was defined as the date of the first psychiatric healthcare visit at which the diagnosis was recorded.

### Exposure

A sibling’s diagnosis of any internalizing disorder (ICD-10: F30–39, F40–48, F93– F94) and any externalizing disorder (F10–19, F90–92) were considered as exposure variables. Numbers of individuals having a sibling with the two diagnostic categories (internalizing, and externalizing disorder) are provided in **eTable 2** in the supplementary material.

### Covariates

We included the following covariates in the analytical models: sex, birth year, birth order, region of residence at birth, any mental disorder in the individual before the sibling’s diagnosis, paternal and maternal age at birth, household disposable income at birth (quintiles), and paternal and maternal history of any mental disorder before the individual’s birth. We additionally adjusted for psychiatric comorbidity in the exposure sibling (i.e., a diagnosis of any other mental disorder [ICD-10 codes F00– F98] before the index child became exposed; yes/no). An example is shown in **appendix 2,** supplement. Missing values for region of residence and household disposable income at birth (≤0.6%) were coded as separate categories.

### Statistical analysis

Sibling mental disorder was modelled as a time-varying exposure. Individuals were considered unexposed until a sibling received a diagnosis of examined disorder. For individuals with multiple siblings diagnosed at different times, exposure began on the date of the earliest sibling diagnosis. Individuals who experienced the outcome before exposure contributed only unexposed person-time, with follow-up ending at the outcome date. Crude incidence rates were calculated separately for exposed and unexposed person-time using time-split data, as the number of cases divided by the total person-years at risk in each exposure category.

We estimated the average magnitude of associations between sibling mental disorders and the outcomes of interest over follow-up. Results are presented as time-invariant HRs and 95% CIs from Cox proportional hazards regression using attained age as the timescale. Exposure to a sibling’s mental disorder was also treated as a time-varying variable, with adjustment for aforementioned covariates (Covariates section). Although the proportional hazard assumption may not hold across the full observed period, the Cox model yields a weighted average of the time-varying hazard ratio under non-proportional hazards^19^.

Time-varying associations between sibling mental disorder and internalizing and externalizing disorders were modelled using flexible parametric survival models (FPM) with two timescales to calculate hazard ratios (HRs) with 95% confidence intervals (CIs) over time^22^, and the same set of covariates were included for adjustment. We used attained age as the reference timescale, and time since a sibling’s mental disorder diagnosis as the secondary timescale^23^. In this model, the baseline hazard function was modelled using a restricted cubic spline with five knots (4 *df; degree of freedom*) placed over the distribution of the reference timescale and three knots (2 *df*) for the secondary timescale^22^.

A cluster-robust variance estimator at the family level was applied to account for the dependency among sibling observations in the FPM and Cox regression models.

We estimated age-specific cumulative incidences of internalizing and externalizing disorders by sibling mental disorder status (sibling’s first diagnosis of an internalizing disorder, or an externalizing disorder) using a multi-state model with the Aalen-Johansen estimator, with death and emigration as competing risks (**eFigure 2**). Sibling diagnosis was modelled as a separate state in the multi-state model, so the cumulative incidence in each exposure status was estimated conditional on being in that state^24^. We interpreted these as the absolute risks (%) of each disorder by attained age, from 1 to 17 years, for a given sibling exposure status. Estimates were not adjusted for covariates.

Data management and analysis was performed using Stata/MP 18.0 (StataCorp, College Station, Texas, USA). The stmt package^25^ in Stata/MP 18.0 was used for estimation of time-varying hazard ratios. The survival package^26^ in R 4.2.2 (R Foundation for Digital Computing, Vienna, Austria) was used for the estimation of cumulative incidences and ggplot2^27^ was used for visualization. A two-sided *P*-value < 0.05 was considered statistically significant. Data analyses were conducted between February 2026 and November 2026.

## Results

At the start of follow-up, our analytical cohort included 364 466 individuals (50.9% male; median age at start of follow-up, 1.0 [IQR, 1.0–3.1]) (**Table 1**). The mean follow-up time was 12.0 (SD, 3.0) years in both analytical cohorts, with a maximum of 17 years. A total of 32 090 (8.8%) and 39 407 (10.8%) individuals had one sibling who was diagnosed with an internalizing disorder and an externalizing disorder during follow-up, respectively.

**Table 1.** Characteristics of study cohorts at start of follow-up.

|  | **No. (%)** |
| **Characteristics** | **Total<br>(N=364 466)** |
|---|---|
| Sex |  |
| Male | 185 668 (50.9%) |
| Female | 178 798 (49.1%) |
| Age at start of follow-up (IQR), y | 1.0 (1.0–3.1) |
| Birthyear |  |
| 2006–2009 | 102 078 (28.0%) |
| 2010–2014 | 187 169 (51.4%) |
| 2015–2017 | 75 219 (20.7%) |
| Birth order |  |
| 1st | 160 168 (43.9%) |
| 2nd | 160 792 (44.1%) |
| ≥3rd | 43 506 (12.0%) |
| County of residence at birth<sup>a</sup> |  |
| Helsinki Metropolitan Area | 111 865 (30.7%) |
| Southern Finland | 69 854 (19.2%) |
| Western Finland | 95 626 (26.2%) |
| Northern and Eastern Finland | 86 581 (23.8%) |
| Missing | 540 (0.1%) |
| Maternal age at birth, y |  |
| <35 | 313 626 (86.1%) |
| ≥35 | 50 840 (13.9%) |
| Paternal age at birth, y |  |
| <35 | 266 476 (73.1%) |
| ≥35 | 98 040 (26.9%) |
| Household disposable income at birth, quantiles |  |
| 1 (lowest) | 72 395 (19.9%) |
| 2 | 72 436 (19.9%) |
| 3 | 72 456 (19.9%) |
| 4 | 72 476 (19.9%) |
| 5 (highest) | 72 483 (19.9%) |
| Missing | 2 220 (0.6%) |
| Paternal history of any mental disorders at birth |  |
| No | 327 765 (89.9%) |
| Yes | 36 701 (10.1%) |
| Maternal history of any mental disorders at birth |  |
| No | 310 069 (85.1%) |
| Yes | 54 397 (14.9%) |

<sup>a</sup>At index child’s birth.

Crude incidence rates were higher among individuals with an affected sibling than among those without, particularly for externalizing disorders (77.4 vs 8.6 per 1000 person-years following a sibling’s internalizing disorder and 111.5 vs 7.4 per 1000 person-years following a sibling’s externalizing disorder) (**Figure 1**). Over the entire follow-up period, a sibling’s internalizing disorder showed a stronger association with internalizing disorders (adjusted HR [aHR], 3.41; 95% CI, 3.24– 3.59) than with externalizing disorders (aHR, 1.30; 95% CI, 1.15–1.46). Following a sibling’s externalizing disorder, the aHRs were 2.27 (95% CI, 2.17–2.37) for internalizing disorders and 2.29 (95% CI, 2.02–2.59) for externalizing disorders (**Figure 1**).

**Figure 1.**
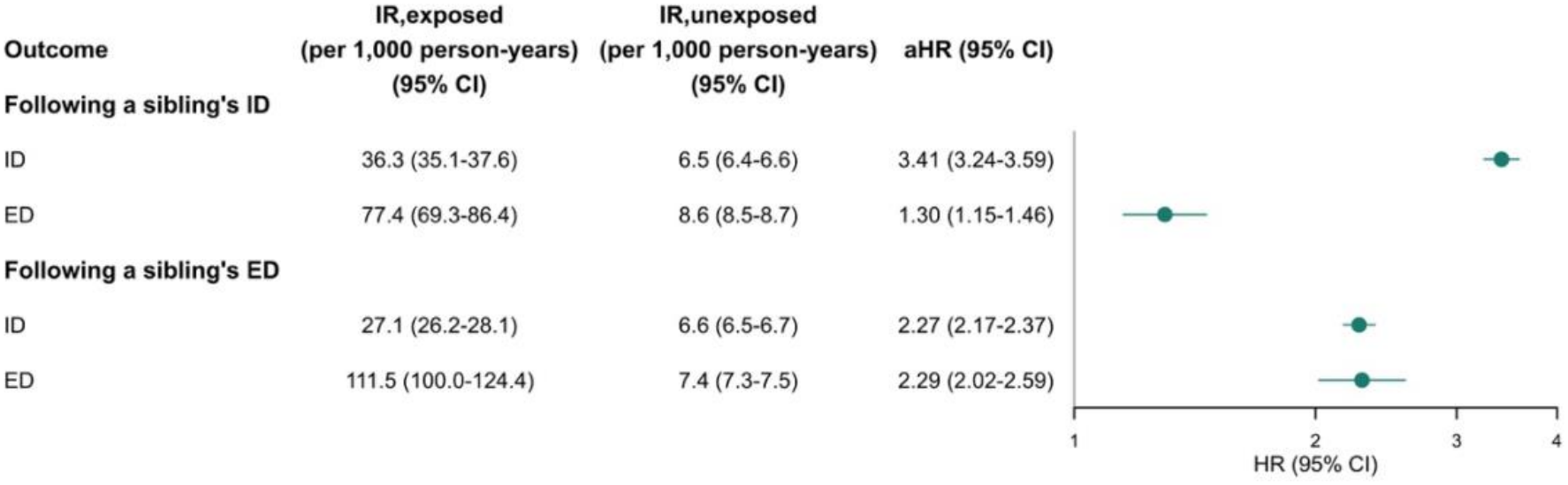
Incidence rates (IRs) and hazard ratios (HRs) of internalizing disorder and externalizing disorders following a sibling’s mental disorder diagnosis. ID: internalizing disorder; ED: externalizing disorder Adjusted for sex, birth year, birth order, region of residence at birth, any mental disorder in the individual before the sibling’s diagnosis, paternal and maternal age at birth, household disposable income at birth (quintiles), paternal and maternal history of any mental disorder before the individual’s birth, and psychiatric comorbidity in the exposure sibling.

Following a sibling’s diagnosis of an internalizing disorder, the adjusted HR (aHR) for internalizing disorder increased over time, from 3.78 (95% CI, 3.49–4.10) initially to 3.89 (2.87–5.25) at 10 years and 6.28 (2.70–14.57) at 17 years after a sibling’s diagnosis. The adjusted HR for externalizing disorders increased from 2.26 (2.08–2.46) to 3.90 (3.44–4.43) 7 years after the sibling’s diagnosis, with confidence intervals widening thereafter (**Figure 2A**).

**Figure 2.**
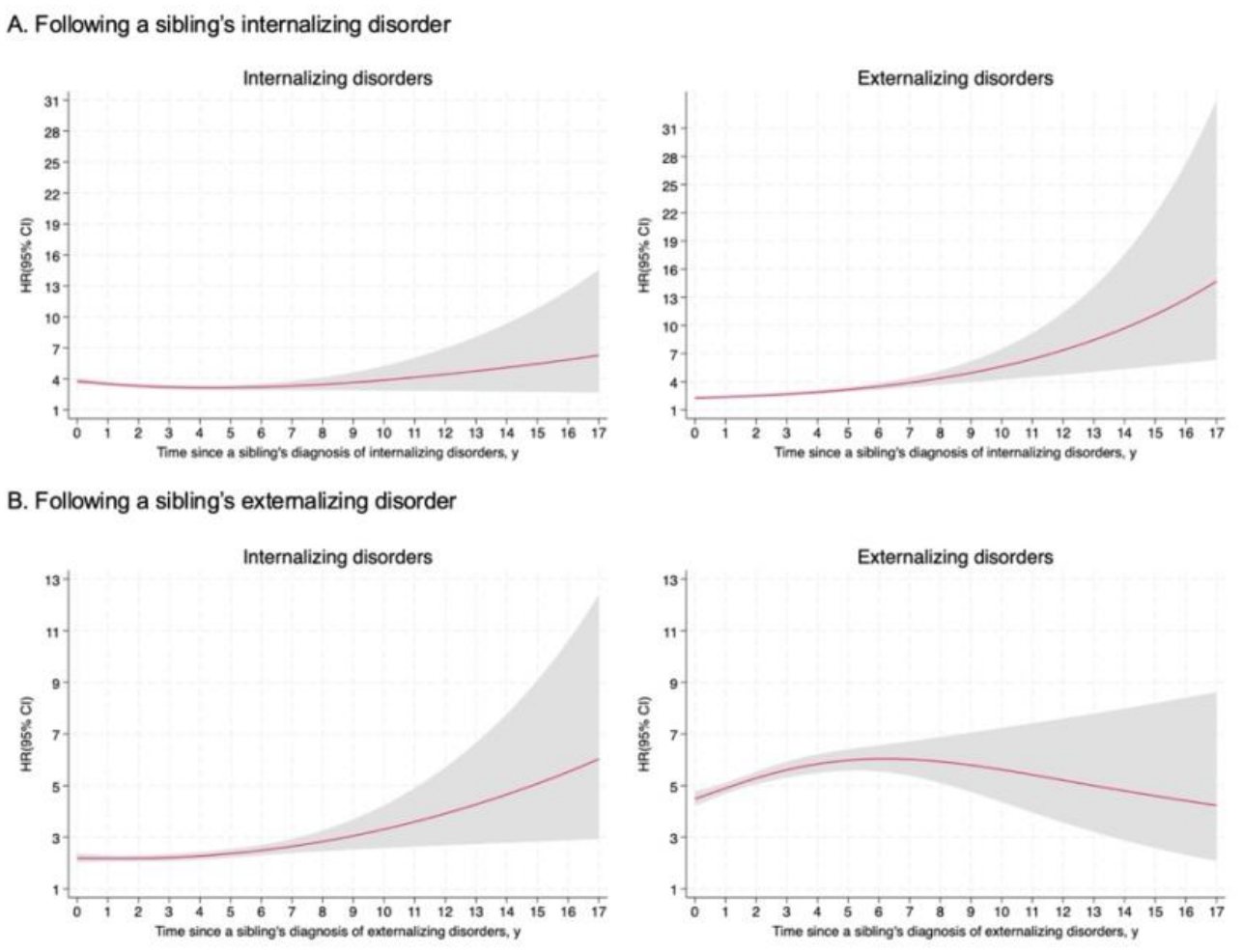
Time-varying hazard ratios (HRs) of internalizing and externalizing disorders following a sibling’s diagnosis of externalizing disorders or internalizing disorders. Adjusted for sex, birth year, birth order, region of residence at birth, any mental disorder in the individual before the sibling’s diagnosis, paternal and maternal age at birth, household disposable income at birth (quintiles), paternal and maternal history of any mental disorder before the individual’s birth, and psychiatric comorbidity in the exposure sibling.

Following a sibling’s diagnosis of an externalizing disorder, the aHR for internalizing disorders remained stable during the first six years (aHR, 2.49, 95% CI 2.30–2.69) and then increased moderately, with wide confidence intervals at later time points. The hazard rate for externalizing showed an inverted U-shape trajectory over follow-up, peaking at six years (aHR, 6.03, 95% CI 5.55–6.55), with confidence intervals also widening at later time points (**Figure 2B**).

Among individuals with a sibling diagnosed with an internalizing disorder (**Figure 3A**), the unadjusted cumulative incidence of internalizing disorders was 15.8% (95% CI, 14.6%–17.3%) by age 10 years and increased to 40.2% (95% CI, 38.8%–41.7%) by age 17 years, compared with 2.9% (95% CI, 2.8%–3.0%) and 15.3% (95% CI, 15.0%–15.5%) among those without an affected sibling. For externalizing disorders, the cumulative incidence began to diverge from age 5 years (1.2% [95% CI, 0.9%–1.8%] among individuals with an affected sibling vs 0.2% [95% CI, 0.2%–0.2%] among those without an affected sibling), with the difference widening throughout adolescence to 34.9% (95% CI, 33.8%–36.1%) vs 14.1% (95% CI, 13.9%–14.3%), respectively, by age 17 years.

**Figure 3.**
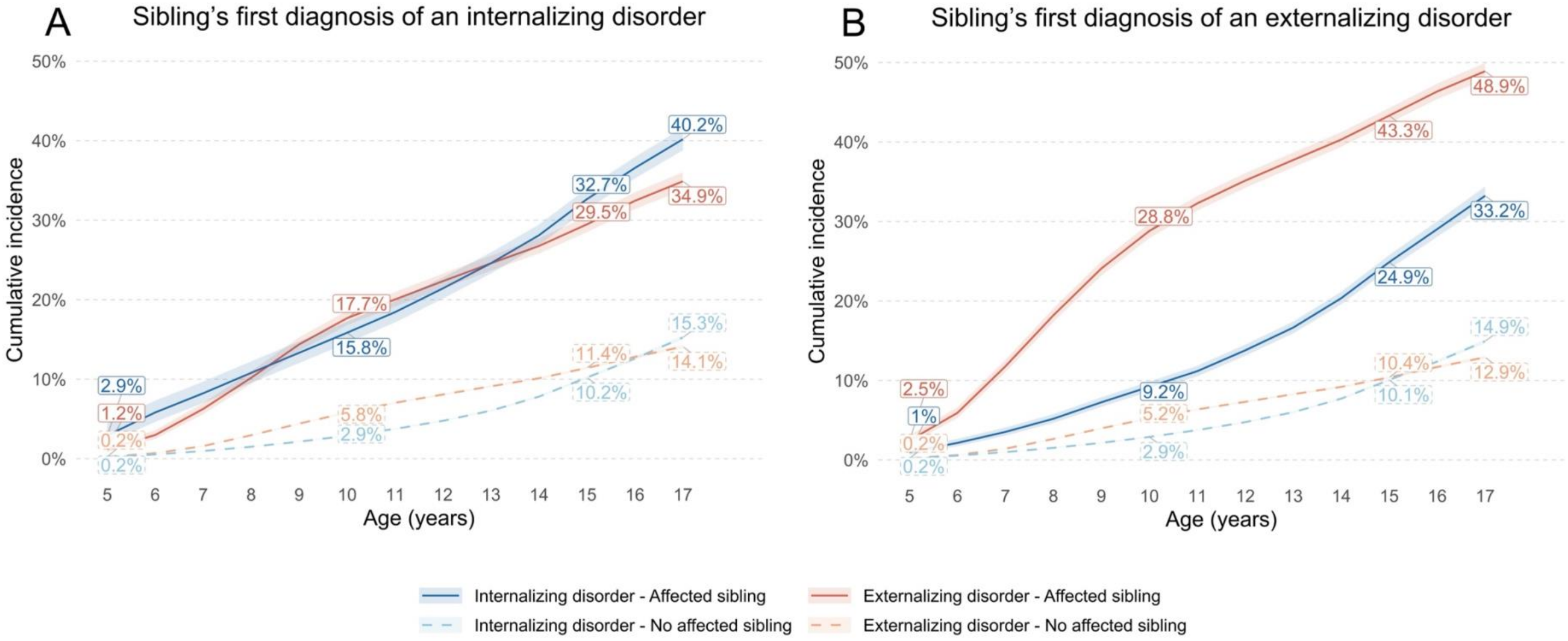
Age-specific cumulative incidences of externalizing or internalizing disorder by a sibling’s mental disorder diagnosis. The cumulative incidence percentage value measures the absolute risks (%) of each disorder by attained age, from 1 to 17 years, according to specific exposure status. For example, the cumulative incidence of internalizing disorders by age 15 years was 32.7% for children with a sibling diagnosed with an internalizing disorder, estimated as the absolute risk in the presence of death and emigration as competing events (A).

Among individuals with a sibling diagnosed with an externalizing disorder (**Figure 3B**), the unadjusted cumulative incidence of internalizing disorders was 9.2% (95% CI, 8.6%–9.9%) by age 10 years and increased to 33.2% (95% CI, 32.1%–34.4%) by age 17 years, compared with 2.9% (95% CI, 2.8%–3.0%) and 14.9% (95% CI, 14.7%–15.2%) among those without an affected sibling. The cumulative incidence of externalizing disorders was 28.8% (95% CI, 27.9%–29.7%) by age 10 years and continued to increase throughout adolescence, reaching 48.9% (95% CI, 47.8%–49.9%) by age 17 years, compared with 5.2% (95% CI, 5.1%– 5.3%) and 12.9% (95% CI, 12.7%–13.1%) among those without an affected sibling.

## Discussion

In this register-based cohort study of 364 466 children and adolescents, having a sibling with an internalizing or externalizing disorder was associated with higher subsequent risks of internalizing and externalizing disorders. For internalizing outcomes, associations following a sibling’s diagnosis strengthened over time. For externalizing outcomes, hazard ratios associated with a sibling’s diagnosis of an internalizing disorder increased over time, whereas those associated with a sibling’s externalizing disorder followed an inverted U-shaped pattern. Cumulative incidence estimates showed a consistently greater burden of internalizing and externalizing disorders among those with a diagnosed sibling.

To date, this is the most comprehensive investigation to examine both relative and absolute risks of internalizing and externalizing disorders following a sibling’s mental disorder diagnosis. One Norwegian study (N=288) reported no significant associations between sibling mental disorders and internalizing or externalizing problems among their (co-)siblings^28^, but its cross-sectional design and small sample size limited interpretation. However, we found higher risks of both internalizing and externalizing disorders among co-siblings. The strongest time-varying association was for externalizing disorders among individuals whose sibling received an externalizing disorder diagnosis within the preceding six years, which may reflect shared genetic susceptibility, environmental influences, and behavioral imitation among siblings^29^. Previous familial aggregation studies have generally focused on single diagnostic categories and report relative risk estimates^9–14,30^. We extend the literature by examining relative and absolute risks across multiple diagnostic categories and their trajectories after a sibling’s diagnosis.

We observed that the time-varying associations with internalizing disorders were larger at later timepoints following a sibling’s mental disorder diagnosis, whereas the associations with externalizing disorders followed an inverted U-shaped trajectory after a sibling’s externalizing disorders. These trajectories may in part reflect the natural course of the disorders among children and adolescents, i.e., most externalizing disorders (e.g., ADHD and conduct disorder) reach their peak in early childhood, and symptoms of internalizing disorders slowly manifest in later adolescence^31^.

The age-specific cumulative incidence estimates have not been previously reported for children with a sibling affected by a mental disorder. Although unadjusted, they show how mental disorders aggregate in families in absolute terms. Cumulative incidences of homotypic exposures and outcomes rose particularly steeply, which may reflect shared familial or genetic factors^32^. Another possible explanation is increased monitoring of siblings’ emotional and behavioral functioning following a child’s diagnosis of an internalizing or externalizing disorder.

Despite the well-established familial aggregation of mental disorders, siblings remain understudied in epidemiological research and clinical practice relative to the parent-child relationship. Qualitative studies have highlighted children’s need for greater support and involvement when a sibling has a mental disorder^33^. Our findings suggest siblings should be considered in clinical care, particularly after a sibling receives a diagnosis. The time-varying associations and increasing cumulative incidences indicate that support needs may emerge soon after diagnosis and addressing them alongside those of the child receiving care could help promote a more family-centered approach to mental health care.

### Strengths and limitations

Linked nationwide Finnish registers enabled the study of a large, population-based cohort with follow-up from childhood through the end of adolescence. The register-based design and time-varying survival analyses reduced differential loss to follow-up, while ascertainment of diagnoses from both primary and secondary health care registers captured a broad spectrum of disorders in the child and adolescent population.

We acknowledge some limitations. First, while we were able to adjust for a comprehensive set of potential confounders in analyses estimating hazard ratios, administrative registers have limited information regarding other potentially relevant confounding factors, such as genetic information, quality of sibling relationships (e.g., closeness, conflicts) and household dysfunction (e.g., neglect, domestic violence), which can lead to unmeasured confounding in the observed associations. Second, to avoid the methodological complexity of time-varying cumulative exposure definitions in the survival analysis framework, we only considered the first diagnosed sibling for determining exposure commencement in scenarios where multiple siblings received a diagnosis at different times. Further studies modeling multiple siblings’ mental disorders would help clarify whether potential dose-response relationships exist.

Third, exposure onset was defined by the sibling’s first recorded mental disorder diagnosis, which may occur after symptom onset. Consequently, the timing of exposure may not reflect when the sibling’s mental disorder first began or when the cohort member was first affected by the sibling’s condition. Finally, differences in Finland’s universal health care system and sociocultural context may limit the generalizability of our findings to other settings.

## Conclusion

This nationwide cohort study of more than 300 000 Finnish children and adolescents found sibling mental disorders were associated with higher rates of internalizing and externalizing disorders among co-siblings, independent of family socioeconomic indicators and mental disorder history. Cumulative incidences of internalizing and externalizing disorders were also consistently higher among those with a diagnosed sibling. These findings highlight the importance of considering siblings in clinical care and providing family-centered support, particularly following a sibling’s diagnosis.

## Data Availability

All data produced in the present study are not available. Data for the present study is property of Statistics Finland and Finnish Institute of Health and Welfare. The data are available from these authorities, but restrictions apply. For more, please see: www.findata.fi and www.stat.fi

## Abbreviations

FPM: flexible parametric model
HR: hazard ratio
95% CI: 95% confidence interval
ICD: International Classification of Disease
ICPC: International Classification of Primary Care

## Statements and Declarations

## Funding/Support

The present study was funded by the Research Council of Finland (354237 to CH; 370659 to KK; 374509 to ME) and the European Union (ERC, MENTALNET, 101040247). Views and opinions expressed are however those of the authors only and do not necessarily reflect those of the European Union or the European Research Council. Neither the European Union nor the granting authority can be held responsible for them.

## Role of the Funder/Support

The funding sources had no role in the design and conduct of the study, collection, management, analysis, and interpretation of the data; preparation, review, or approval of the manuscript; and decision to submit the manuscript for publication.

## Conflict of interest disclosure

All authors declare no conflict of interest.

## Author Contributions

Ms Yang and Dr Hakulinen had full access to all of the data in the study and take responsibility for the integrity of the data and the accuracy of the data analysis.

Concept and design: Yang, Hakulinen, Komulainen.

Acquisition, analysis, or interpretation of data: All authors.

Drafting of the manuscript: Yang, Hakulinen, Komulainen.

Critical revision of the manuscript for important intellectual content: All authors.

Statistical analysis: Yang.

Obtained funding: Hakulinen, Komulainen, Elovainio.

Administrative, technical, or material support: Hakulinen, Komulainen, Gutvilig.

Supervision: Hakulinen, Komulainen.

## Data Sharing Statement Data available

No

## Additional Information

Explanation for why data not available: Data for the present study is property of Statistics Finland and Finnish Institute of Health and Welfare. The data are available from these authorities, but restrictions apply. For more, please see: www.findata.fi and www.stat.fi

## Notes

### Competing Interest Statement

The authors have declared no competing interest.

### Author Declarations

Ethics Committee/IRB of the Finnish Institute of Health and Welfare gave ethical approval for this work.

## References

1. Xu J jie, Ding L yu, Sun C cong, et al. The burden of mental disorders, substance use disorders, and self-harm among youths globally: findings from the 2021 Global Burden of Disease study. Transl Psychiatry. 2025;15(1):346. doi:10.1038/s41398-025-03533-x

2. McGorry PD, Mei C, Dalal N, et al. The Lancet Psychiatry Commission on youth mental health. Lancet Psychiatry. 2024;11(9):731–774. doi:10.1016/S2215-0366(24)00163-9

3. Hakulinen C, Gutvilig M, Niemi R, et al. Associations of mental disorders in children with parents’ subsequent mental disorders: nationwide cohort study from Finland and Denmark. The British Journal of Psychiatry. Published online January 15, 2025:1–8. doi:10.1192/bjp.2024.249

4. Komulainen K, Niemi R, Gutvilig M, et al. Association of a child’s mental disorder with parental income and employment: analysis of nationwide register-based cohorts in Finland and Denmark. BMJ Mental Health. 2025;28(1):e301701. doi:10.1136/bmjment-2025-301701

5. Yang W, Komulainen K, Niemi R, et al. Four major psychiatric disorders in childhood and early adulthood and siblings’ subsequent socioeconomic status: a nationwide register study. Soc Psychiatry Psychiatr Epidemiol. Published online September 27, 2025. doi:10.1007/s00127-025-02997-y

6. Brody GH. SIBLING RELATIONSHIP QUALITY: Its Causes and Consequences. Annu Rev Psychol. 1998;49(1):1–24. doi:10.1146/annurev.psych.49.1.1

7. Dunifon R, Musick K, Fomby P. Siblings and children’s time use in the United States. Demogr Res. 2017;37(49):1611–1624. doi:10.4054/DemRes.2017.37.49

8. Buist KL, Deković M, Prinzie P. Sibling relationship quality and psychopathology of children and adolescents: A meta-analysis. Clin Psychol Rev. 2013;33(1):97–106. doi:10.1016/j.cpr.2012.10.007

9. Sandin S, Lichtenstein P, Kuja-Halkola R, Larsson H, Hultman CM, Reichenberg A. The Familial Risk of Autism. JAMA. 2014;311(17):1770. doi:10.1001/jama.2014.4144

10. Chen Q, Brikell I, Lichtenstein P, et al. Familial aggregation of attention-deficit/hyperactivity disorder. Journal of Child Psychology and Psychiatry. 2017;58(3):231–239. doi:10.1111/jcpp.12616

11. Browne HA, Hansen SN, Buxbaum JD, et al. Familial Clustering of Tic Disorders and Obsessive-Compulsive Disorder. JAMA Psychiatry. 2015;72(4):359. doi:10.1001/jamapsychiatry.2014.2656

12. Skoglund C, Tiger A, Rück C, et al. Familial risk and heritability of diagnosed borderline personality disorder: a register study of the Swedish population. Mol Psychiatry. 2021;26(3):999–1008. doi:10.1038/s41380-019-0442-0

13. Gronemann FH, Jacobsen RK, Wium-Andersen MK, Jørgensen MB, Osler M, Jørgensen TSH. Association of Familial Aggregation of Major Depression With Risk of Major Depression. JAMA Psychiatry. 2023;80(4):350. doi:10.1001/jamapsychiatry.2022.4965

14. Song J, Bergen SE, Kuja-Halkola R, Larsson H, Landén M, Lichtenstein P. Bipolar disorder and its relation to major psychiatric disorders: A family-based study in the Swedish population. Bipolar Disord. 2015;17(2):184–193. doi:10.1111/bdi.12242

15. Caspi A, Houts RM, Ambler A, et al. Longitudinal Assessment of Mental Health Disorders and Comorbidities Across 4 Decades Among Participants in the Dunedin Birth Cohort Study. JAMA Netw Open. 2020;3(4):e203221. doi:10.1001/jamanetworkopen.2020.3221

16. McGorry PD, Mei C. Clinical staging for youth mental disorders: progress in reforming diagnosis and clinical care. Annu Rev Dev Psychol. 2021;3:15–39.

17. Caspi A, Houts RM, Tegner Anker AS, et al. Why psychopathology research should avoid studying one mental disorder at a time: An intergenerational and developmental evidence base for understanding “p”. Journal of Psychopathology and Clinical Science. 2026;135(4):461–494. doi:10.1037/abn0001042

18. Achenbach TM, Ivanova MY, Rescorla LA, Turner L V., Althoff RR. Internalizing/Externalizing Problems: Review and Recommendations for Clinical and Research Applications. J Am Acad Child Adolesc Psychiatry. 2016;55(8):647–656. doi:10.1016/j.jaac.2016.05.012

19. Schemper M, Wakounig S, Heinze G. The estimation of average hazard ratios by weighted Cox regression. Stat Med. 2009;28(19):2473–2489. doi:10.1002/sim.3623

20. Suokas K, Gutvilig M, Lumme S, Pirkola S, Hakulinen C. Enhancing the accuracy of register-based metrics: Comparing methods for handling overlapping psychiatric register entries in Finnish healthcare registers. Int J Methods Psychiatr Res. 2024;33(2). doi:10.1002/mpr.2029

21. Suokas K, Niemi R, Gutvilig M, et al. Lifetime incidence and age of onset of mental disorders, and 12-month service utilization in primary and secondary care: a Finnish nationwide registry study. Epidemiol Psychiatr Sci. 2025;34:e31. doi:10.1017/S2045796025100061

22. Lambert PC, Royston P. Further Development of Flexible Parametric Models for Survival Analysis. The Stata Journal: Promoting communications on statistics and Stata. 2009;9(2):265–290. doi:10.1177/1536867X0900900206

23. Batyrbekova N, Bower H, Dickman PW, et al. Modelling multiple time-scales with flexible parametric survival models. BMC Med Res Methodol. 2022;22(1). doi:10.1186/s12874-022-01773-9

24. Andersen PK, Keiding N. Multi-state models for event history analysis. Stat Methods Med Res. 2002;11(2):91–115. doi:10.1191/0962280202SM276ra

25. Bower H, Andersson TML, Crowther MJ, Lambert PC. Flexible parametric survival analysis with multiple timescales: Estimation and implementation using stmt. Stata Journal. 2022;22(3):679–701. doi:10.1177/1536867X221124552

26. Therneau TM, Grambsch PM. Modeling Survival Data: Extending the Cox Model. Springer; 2000.

27. Wickham H. Ggplot2: Elegant Graphics for Data Analysis. Springer; 2016. doi:10.1007/978-3-319-24277-4

28. Fredriksen T, Orm S, Prentice CM, et al. Disorder Type and Severity as Predictors of Mental Health in Siblings of Children with Chronic Disorders. J Autism Dev Disord. Published online 2025. doi:10.1007/s10803-025-06771-6

29. Her Y, Batur ZZ, Vergauwen J, Mortelmans D. Siblings’ similarities and dissimilarities: A review of theoretical perspectives and empirical insights. J Fam Theory Rev. 2021;13(4):447–462. doi:10.1111/jftr.12436

30. Pedersen CB, Pedersen MG, Antonsen S, et al. Absolute and relative risks of mental disorders in families: a Danish register-based study. Lancet Psychiatry. 2025;12(8):590–599. doi:10.1016/S2215-0366(25)00196-8

31. Costello EJ, Mustillo S, Erkanli A, Keeler G, Angold A. Prevalence and Development of Psychiatric Disorders in Childhood and Adolescence. Arch Gen Psychiatry. 2003;60(8):837. doi:10.1001/archpsyc.60.8.837

32. Kendler KS, Lönn SL, Maes HH, Lichtenstein P, Sundquist J, Sundquist K. A Swedish Population-Based Multivariate Twin Study of Externalizing Disorders. Behav Genet. 2016;46(2):183–192. doi:10.1007/s10519-015-9741-7

33. Sommantico M, Lacatena M, Postiglione J, Parrello S. A qualitative meta-analysis on the lived experience of siblings of persons with mental illness. Front Psychol. 2026;17. doi:10.3389/fpsyg.2026.1787699

